# Community Adolescent Treatment Supporters and Antiretroviral Treatment Adherence among Adolescents and Young People Living with HIV in Kilifi County, Kenya

**DOI:** 10.64898/2026.12.24.26371420

**Authors:** Stevenson K. Chea, Moses M. Ngari, Christine M. Mwamsidu, Deche Sanga, Geoffrey Katana, Fredrick M. Thuva, George U. Onyango, Catherine Kamau, Osman A. Abdullahi

## Abstract

**Background:** The community adolescent treatment supporters (CATS) strategy was introduced to address factors influencing antiretroviral treatment (ART) adherence among adolescents and young people living with HIV (AYPLHIV). Much less has been done to document the challenges and opportunities of the CATS strategy in Kilifi County which hinder intervention planning. The study aimed to identify factors associated with ART adherence among AYPLHIV as well as explore the challenges and opportunities of the CATS strategy in improving ART adherence among AYPLHIV in Kilifi County.

**Methods:** A mixed methods design incorporating quantitative and qualitative approaches was used. Quantitative data were collected through a survey among AYPLHIV aged 10‒24 years enrolled in the comprehensive care clinics within the selected facilities. For the qualitative component, Focus group discussions (FGDs) were conducted among purposively selected AYPLHIV and CATS. Further, in depth interviews (IDIs) were conducted among health care managers. Regression models were used to assess factors associated with ART adherence. For qualitative data, a thematic analysis approach was adopted.

**Results:** Among 172 participants, 70 (41%) received CATS support and 102 (59%) standard care. Complete ART adherence was reported by 77% of CATS recipients and 67% receiving standard care (p=0.14). Missing ARVs in the previous month was less common among CATS recipients (66% vs 94%; p<0.001), although the adjusted association was not statistically significant (aRR 0.73, 95% CI 0.51–1.04). Qualitative findings highlighted regular follow-up, peer support, treatment education and encouragement as perceived benefits of CATS. However, stigma, financial constraints, drug side effects, treatment fatigue and competing school commitments hindered adherence. Implementation challenges included inadequate CATS staffing, low or absent remuneration and uncertain programme financing, with substantial reliance on partner support. Participants emphasized the need for sustained government funding and stronger programme support to maintain CATS services.

**Conclusion:** CATS may provide valuable peer-led support for ART adherence among AYPLHIV, although its independent effect remains uncertain. Integrating youth-friendly peer support into HIV services, alongside sustainable government financing and efforts to address social and structural barriers, may strengthen ART adherence and continuity of care.

## Background

At the end of 2024, the number of new HIV infections had declined by 40% in the general population while AIDS-related deaths had declined by 56% globally since 2010 [1]. Despite this progress, global estimates suggest that there were 1.3 million new HIV infections in the general population in 2024 pointing to gaps in HIV prevention [1]. Sub Saharan Africa remains disproportionately affected as it is home to an estimated 50% of all people who acquired HIV globally in 2024 [1]. An estimated 1.7 million adolescents aged 10-19 years were living with HIV in 2019 with approximately 80% living in Sub Saharan Africa [2]. In Kenya, approximately 80, 000 adolescents aged 10-19 years were living with HIV in 2025 [3].

Antiretroviral therapy (ART) adherence is one of the main determinants of viral suppression. Due to their developing brain, adolescents and young people living with HIV (AYPLHIV) are more prone to risk taking behavior including poor engagement with health care services which impact adherence to ART [4]. Apart from risk taking behavior, ART adherence in adolescents and young people is shaped by a myriad of factors including personal factors like positive treatment outcome [5], trust in the treatment [6], improvement in health status [7], improvement in CD4 count [5, 8], motivation and education from health care workers, reduction in pill burden and peer community support [5, 7], better understanding of the disease [7] and use of daily reminders [5, 6, 9–11]. Others include sociocultural factors, side effects of ART, ART regimen and ART dosing [8, 9, 12–16].

The community adolescent treatment supporters (CATS) strategy was introduced to address factors influencing ART adherence among adolescents and young people such as stigma, lack of social support, self–reported missed doses and forgetfulness [17–20]. AYPLHIV may experience particular challenges related to disclosure and the transition towards independent management of their treatment. Stigma and the level of social support provided by care givers can influence AYPLHIV ART taking behavior [21, 22]. The CATS strategy involves trained AYPLHIV providing peer-based adherence and psychosocial support to other AYPLHIV [23]. CATS provide support through a couple of activities including weekly home visits during which the allocated CATS provide HIV and ART information and counselling as well as monitor the patients’ adherence and general well-being [24]. Additionally, in the event that the patient is unwell or face difficulties with adherence, the CATS would refer him/her to the CATS mentor. The mentor would then liaise with the health facility for follow-up [24]. A randomized clinical trial in Zimbabwe found that adolescents on CATS support had improved ART adherence, linkage to services, retention in care and better psychosocial well-being compared to their counterparts who were on standard care [23].

The CATS strategy has had varied experiences including adolescents not being supported by their community in accessing quality treatment and care and inadequate care giver capacity [25, 26]. Further, CATS may be unable to reach young people at their point of need in a confidential, safe manner and ensure that they are linked to the services they need. Overall, the CATS strategy aims at improving ART adherence, psycho-social well-being, linkage and retention in care among AYPLHIV[23]. In Kenya, the National HIV treatment guidelines recognize the importance of treatment supporters, peer and psychosocial support in addressing ART adherence challenges among AYPLHIV [22, 27]. Nonetheless, much less has been done to document the challenges and opportunities of the CATS strategy in Kilifi County which hinder intervention planning. Documenting experiences with the CATS strategy may help identify implementation barriers and opportunities for strengthening adolescent friendly HIV treatment services. The current study aimed to assess factors associated with ART adherence among AYPLHIV as well as explore the challenges and opportunities of the CATS strategy in improving ART adherence among AYPLHIV in Kilifi County.

## Methods

### Study design

A mixed methods design incorporating quantitative and qualitative approaches was used. Quantitative data were collected through a survey while qualitative data were collected through FGDs and IDIs.

### Study setting and population

The study was conducted in Kilifi County located in the coastal region of Kenya. Specifically, it was conducted in four public health facilities, two of whom have the CATS program (Kilifi County Referral Hospital and Mtondia dispensary) and the other two on standard care (Matsangoni model health centre and Timboni dispensary). The CATS programme is a community-based intervention to scale up HIV care outcomes among AYPLHIV. HIV-infected AYPLHIV are trained on a range of activities including as peer counsellors [23]. The trained AYPLHIV are known as CATS [23]. While AYPLHIV on standard care receive the routine Ministry of Health care package at the health facility that includes ART provision, clinical monitoring, adherence counselling, psychosocial assessment, treatment literacy, disclosure support and referral services,[27] those on CATS programme receive additional care through structured community-based support from assigned CATS including weekly home visits in which the CATS monitor adherence and well-being and referral when additional assistance is needed. The study population comprised AYPLHIV aged 10‒24 years currently enrolled in the comprehensive care clinics within the selected facilities. In both health centers, the number of AYPLHIV to be recruited was selected proportionally to the total AYPLHIV registered in the health centers. After obtaining the number of participants to be recruited in each health center, the AYPLHIV register was used to randomly select study participants. Participants were included if they were AYPLHIV age 10-24 years, on ART and provided informed consent. For the qualitative component, FGDs were conducted among purposively selected AYPLHIV and CATS. Further, in depth interviews (IDIs) were conducted among health care managers.

### Sample size estimation

Previous studies from Kenya have reported suboptimal retention in HIV care among AYPLHIV receiving ART. For instance, a study conducted in Homa Bay and Turkana Counties in 2022 reported that only 44.6% of AYPLHIV receiving ART were active in care at the end of the study period [28]. Similarly, a 32.2% cumulative incidence of loss to follow up was reported among AYPLHIV in three regions of Kenya [29]. Based on these estimates, we assumed a baseline retention rate of 37% among youths receiving antiretroviral therapy (ART), and hypothesized that the CATS programme would increase retention to 56%, representing an absolute improvement of 19 percentage points (approximately a 50% relative increase). Assuming a two-sided significance level of 5% and 80% statistical power, the estimated minimum sample size was 214 participants, with 107 participants allocated to the CATS programme and 107 to standard care.

### Data collection tools and procedure

Quantitative data was collected in a private room within the selected health facilities by trained research assistants using a structured questionnaire designed on mobile devices with kobo collect android application (kobo inc. [2023]. kobo collect [mobile application].https://www.kobotoolbox.org/). This allowed data capture in real time. The database in kobo collect had inbuilt validation checks to minimize errors in data capture.

Qualitative data was collected from FGDs and IDIs conducted within a private room in the selected health centers by trained research assistants using an interview guide. Each FGD took approximately one hour. Focus groups discussion involved AYPLHIV in the selected health facilities.

Key informants included health service providers and community health workers from the participating health facilities, and teachers and local provincial administrators within Kilifi North sub-county in Kilifi County, Kenya. Data collection took place between 20^th^ April to 10^th^ June 2024.

### Data analysis

Quantitative data that were categorical are reported as frequencies and percentages while the continuous variables are reported as mean (SD) or median (IQR). Chi-square test was used to compare categorical variables between AYPLHIV on CATS and those on standard care. ART adherence was reported using two variables: a) reported adherence to ART which was self-reported as either 100% compliance or no compliance and b) self-reported missing ARVs in the last month (reported as either never missed versus missed). Retention in treatment was reported using one question: how closely did you follow your specific schedule in previous month with two responses: a) not at all and b) all the time.

ART adherence and retention in treatment were compared between those on CATS and those on standard care using two sample test of proportions. We used the missed versus not missed ARVs in the last month as proxy for ART adherence because it self-reported a fixed period of recall time.

Using the binary proxy for ART adherence, we ran a generalized linear model with binomial probability for the dependent variable and log-transformed the regression coefficients into relative risks (RR). For the multivariable regression model, we used a backward stepwise approach to select independent variables to be retained using a threshold of P-value <0.2.

All the quantitative analyses were conducted using STATA version 17.0 (StataCorp, College Station, TX, USA).

For qualitative data, a thematic analysis approach was adopted. First, the audios were transcribed in their original language. The transcripts were then loaded on QDA miner lite version 2.0.9 (Provalis research, 2016, https://provalisresearch.com) for coding based on the data and objectives. Initial codes were collapsed to generate fine codes. Quotes illustrating each theme were extracted and summarized in a table together with their corresponding themes.

### Ethical considerations

Study participants aged 18 years and above provided written informed consent. Those below 18 years provided assent while their parents/guardians provided written informed consent. The study received ethical approval from AMREF ethics and scientific review committee (ESRC P1502/2023).

## Results

### Quantitative results

#### Sociodemographic characteristics of study participants

The study recruited 172 AYPLHIV, out of whom 102/172 (59%) were on standard care while 70/172 (41%) were on CATS. Overall, 115/172 (67%) were female and 112/172 (65%) were ≥18 years old while 89/172 (52%) were not in school at the time of data collection. Twelve AYPLHIV had any comorbidity which included: 5 tuberculosis (TB), 3 anaemia and 4 asthma cases. There were 14/172 (8.1%) AYPLHIV on drugs (alcohol and smoking). A total of 53/172 (31%) had had HIV for more than ten years. The distribution of age in years, currently in school, marital status, years since HIV diagnosis and presence of any comorbidity was different between AYPLHIV on standard care and those on CATS (Table 1).

**Table 1:** Characteristics of AYPLHIV (n=172)

| Characteristics | All AYPLHIV (n=172) | CATS status |  | P value |
|  |  | Standard care (n=102) | On CATS (n=70) |  |
|---|---|---|---|---|
| Sex |  |  |  |  |
| Male | 57 (33) | 30 (29) | 37 (39) | 0.21 |
| Female | 115 (67) | 72 (71) | 43 (61) |  |
| Age in years |  |  |  |  |
| <18 | 60 (35) | 28 (27) | 32 (46) | 0.01 |
| ≥18 | 112 (65) | 74 (73) | 38 (54) |  |
| Highest education level |  |  |  |  |
| None | 25 (15) | 17 (17) | 8 (11) | 0.31 |
| Primary school | 100 (58) | 62 (61) | 38 (54) |  |
| Secondary school | 37 (22) | 19 (19) | 18 (26) |  |
| Tertiary | 10 (5.8) | 4 (3.9) | 6 (8.6) |  |
| Currently in school |  |  |  |  |
| No | 89 (52) | 62 (61) | 27 (39) | 0.004 |
| Yes | 83 (48) | 40 (39) | 43 (61) |  |
| Occupation |  |  |  |  |
| Unemployed | 119 (69) | 56 (55) | 63 (90) | <0.001 |
| Employed | 53 (31) | 46 (45) | 7 (10) |  |
| Marital status |  |  |  |  |
| Single | 106 (62) | 55 (54) | 51 (73) | 0.01 |
| Married/Divorced | 66 (38) | 47 (46) | 29 (27) |  |
| Religion |  |  |  |  |
| Christian | 147 (85) | 88 (86) | 59 (84) | 0.72 |
| Muslim | 25 (15) | 14 (14) | 11 (16) |  |
| Years since HIV diagnosis |  |  |  |  |
| <5 | 94 (55) | 73 (72) | 21 (30) | <0.001 |
| 5 to 9 | 25 (15) | 8 (7.8) | 17 (24) |  |
| ≥10 | 53 (31) | 21 (21) | 32 (46) |  |
| Presence of any comorbidity |  |  |  |  |
| No | 160 (93) | 99 (97) | 61 (87) | 0.01 |
| Yes | 12 (7.0) | 3 (2.9) | 9 (13) |  |
| Currently taking drugs |  |  |  |  |
| No | 158 (92) | 95 (93) | 63 (90) | 0.46 |
| Yes | 14 (8.1) | 7 (6.9) | 7 (10) |  |
| Own a phone |  |  |  |  |
| No | 52 (30) | 36 (35) | 16 (23) | 0.22 |
| Own one | 74 (43) | 41 (40) | 33 (47) |  |
| Access to one | 46 (27) | 25 (25) | 21 (30) |  |
| Who do you live and share main meals with |  |  |  |  |
| Parent | 92 (53) | 50 (49) | 42 (60) | 0.02 |
| Relative/spouse | 51 (30) | 28 (27) | 23 (33) |  |
| Stay alone | 29 (17) | 24 (24) | 5 (7.1) |  |
| Person taking care of you and reminding you to take your medication |  |  |  |  |
| Parent | 73 (42) | 37 (36) | 36 (51) | 0.07 |
| Relative/spouse | 50 (29) | 30 (29) | 20 (29) |  |
| None | 49 (28) | 35 (34) | 14 (20) |  |
| Number of AYPLHIV support groups |  |  |  |  |
| None | 69 (40) | 60 (59) | 9 (13) | <0.001 |
| One | 60 (35) | 31 (30) | 29 (41) |  |
| >1 | 43 (25) | 11 (11) | 32 (46) |  |
| Distance to the ART clinic (Km) |  |  |  |  |
| ≤1 | 39 (23) | 22 (22) | 17 (24) | 0.46 |
| 2 to 5 | 107 (62) | 67 (66) | 40 (57) |  |
| >5 | 26 (15) | 13 (13) | 13 (19) |  |
| Use of reminders to take ARVs |  |  |  |  |
| No | 17 (14) | 7 (6.9) | 10 (14) | 0.11 |
| Yes | 155 (90) | 95 (93) | 60 (85) |  |
| Other problems or illness currently |  |  |  |  |
| No | 147 (85) | 92 (90) | 55 (79) | 0.03 |
| Yes | 25 (15) | 10 (9.8) | 15 (21) |  |

P-values are from chi-square test of association.

#### Factors influencing treatment adherence among AYPLHIV in Kilifi County

Among AYPLHIV on CATs, 54 (77%) reported 100% compliance with ARVs while 68 (67%) of those on standard care reported the same: proportion difference of 10.5 (95% CI -3.0 to 23.9), P-value=0.14.

AYPLHIV on CATs had a significantly lower proportion of missing ARVs in the last month compared to those on standard care (n=46, 66%) *vs* (n=96, 94%) respectively: proportion difference of -28.4 (95% CI -40.4 to -16.4), P-value<0.001.

The proportion of AYPLHIV who followed specific schedule in previous month was lower among those on CATs 53 (76%) than on standard care 93 (91%): proportion difference of -15.5 (95%CI -26.9 to -4.0), P-value=0.005 (Table 2).

**Table 2:**
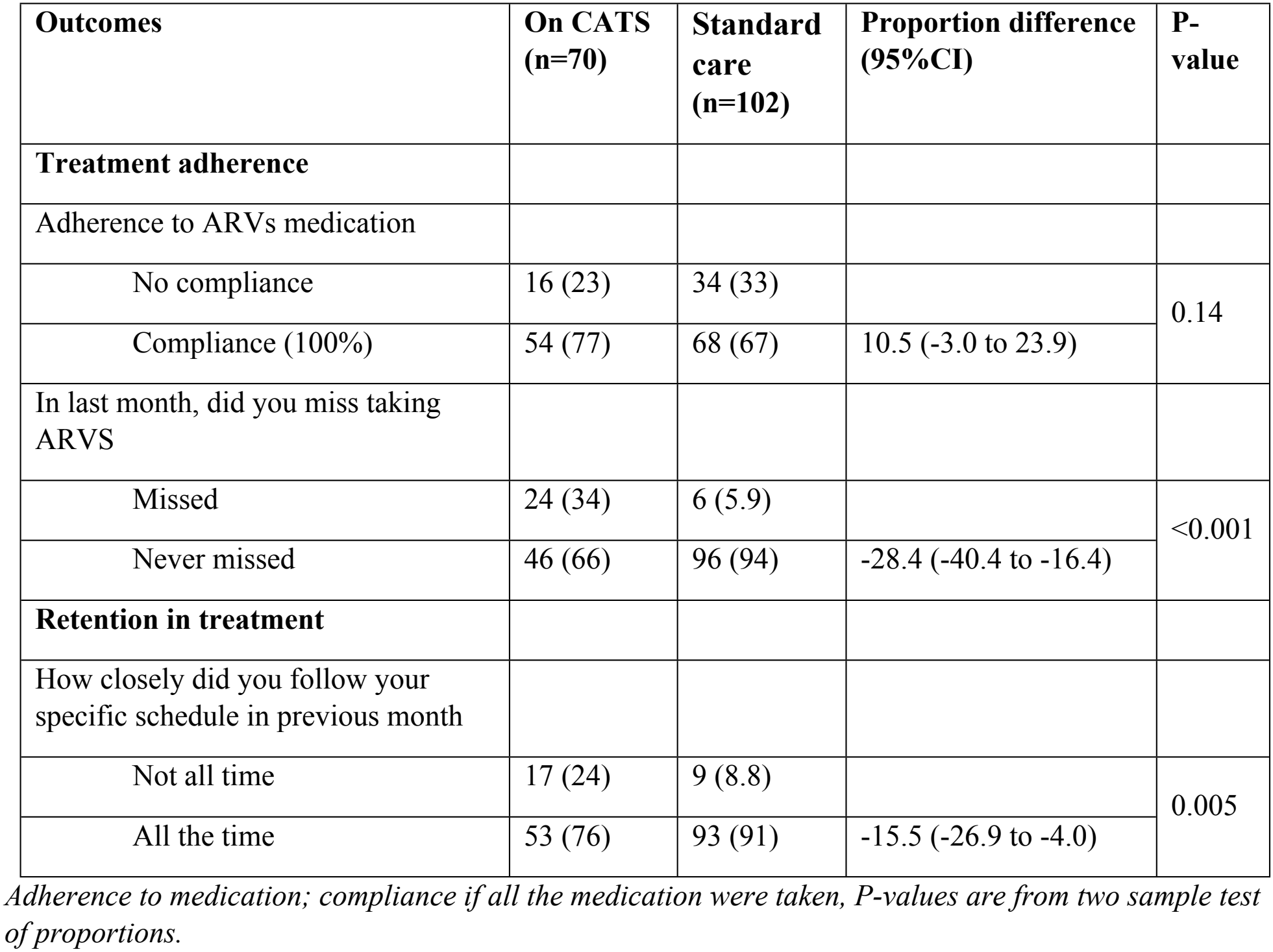
Factors influencing treatment adherence among AYPLHIV in Kilifi County (n=172).

| **Outcomes** | **On CATS (n=70)** | **Standard care (n=102)** | **Proportion difference (95%CI)** | **P-value** |
|---|---|---|---|---|
| **Treatment adherence** |  |  |  |  |
| Adherence to ARVs medication |  |  |  |  |
| No compliance | 16 (23) | 34 (33) |  | 0.14 |
| Compliance (100%) | 54 (77) | 68 (67) | 10.5 (-3.0 to 23.9) |  |
| In last month, did you miss taking ARVS |  |  |  |  |
| Missed | 24 (34) | 6 (5.9) |  | <0.001 |
| Never missed | 46 (66) | 96 (94) | -28.4 (-40.4 to -16.4) |  |
| **Retention in treatment** |  |  |  |  |
| How closely did you follow your specific schedule in previous month |  |  |  |  |
| Not all time | 17 (24) | 9 (8.8) |  | 0.005 |
| All the time | 53 (76) | 93 (91) | -15.5 (-26.9 to -4.0) |  |

*Adherence to medication; compliance if all the medication were taken, P-values are from two sample test of proportions.*

The reported reasons why ARVS were missed included: forgot (n=7), shortage in the clinic (n=6), clinic too far/distance (n=5), fear of side effects (n=2), had travelled (n=3) and lack of food (n=2). The reported reasons for missing a scheduled clinic visit were: forgot (n=13), lack of time (n=7), stigma (n=3), no fare to visit the clinic (n=2) and was sick (n=1).

In the bivariate analysis, being on CATS was associated with 30% lower risk of missing ARVs in the last one month, Crude Relative Risk – CRR 0.70 (95% CI 0.49‒0.98), P-value=0.04. However, use of reminders to take ARVs was associated with 2.49 (95% CI 1.10‒5.63) risk of missing ARVs in the last one month.

In the multivariable analysis, the effects of being on CATS on missing to take ARVs in the last one month attenuated, adjusted Relative Risk – aRR 0.73 (95%CI 0.51‒1.04). Use of reminders to take ARVs was associated with more than 2-fold risk of missing ARVs in the last one month, aRR 2.34 (95%CI 1.03‒5.31). No other factors were associated with missing ARVs in the last one month (Table 3).

**Table 3:**
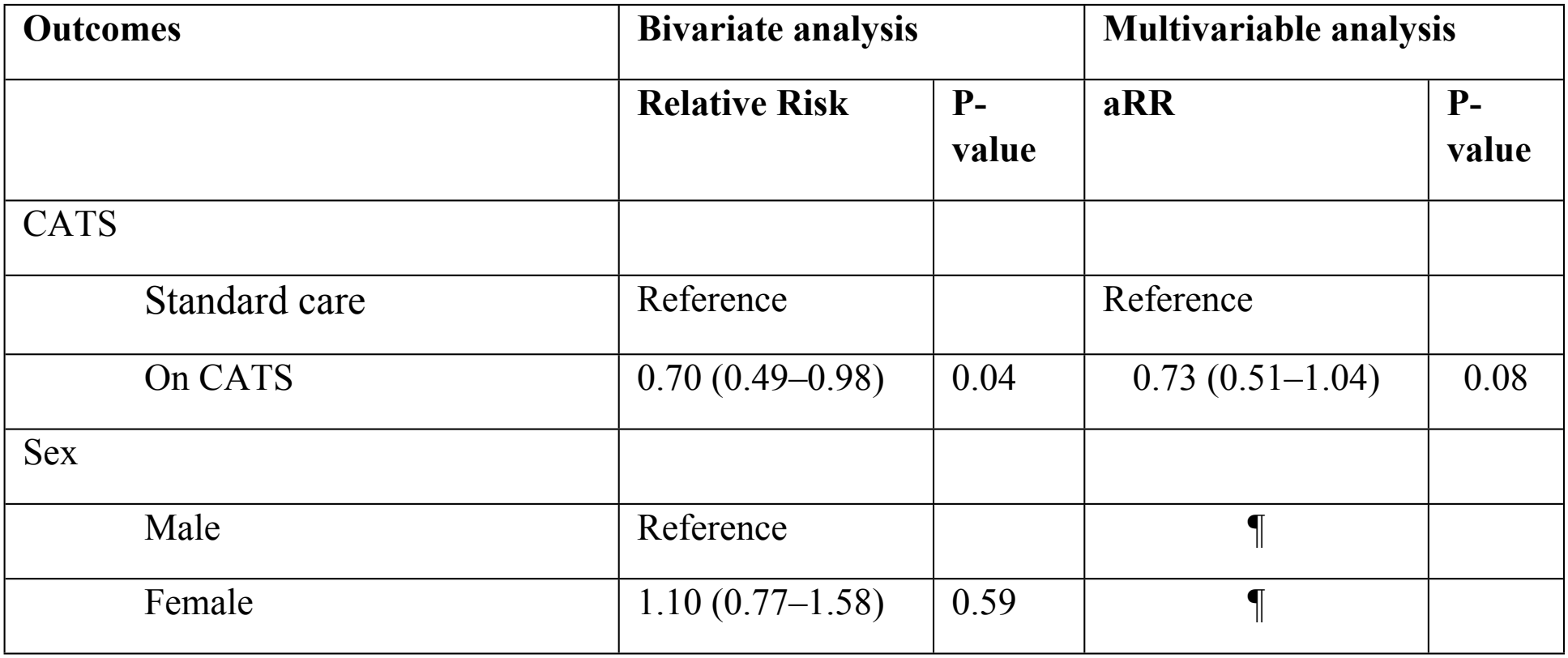
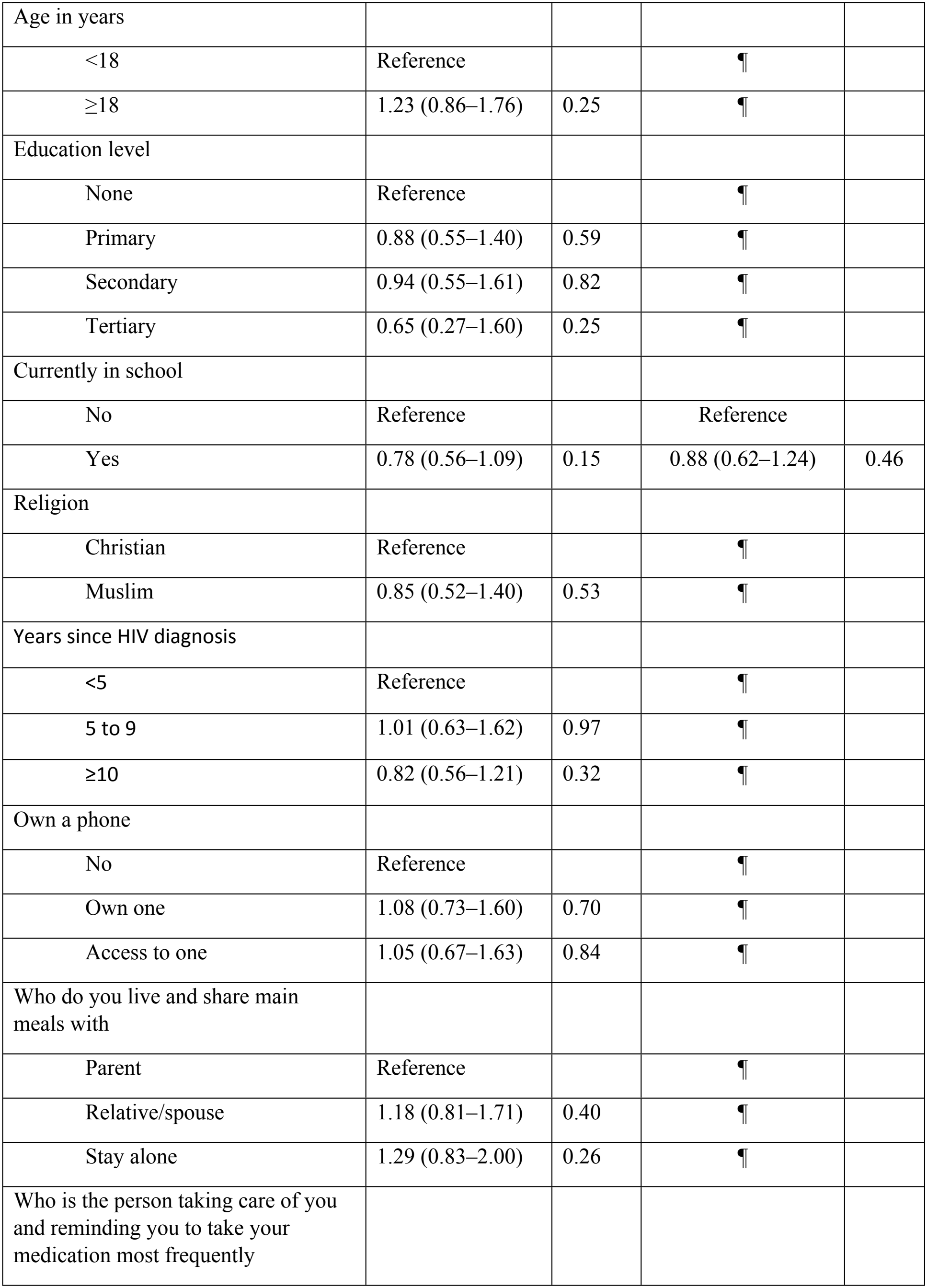
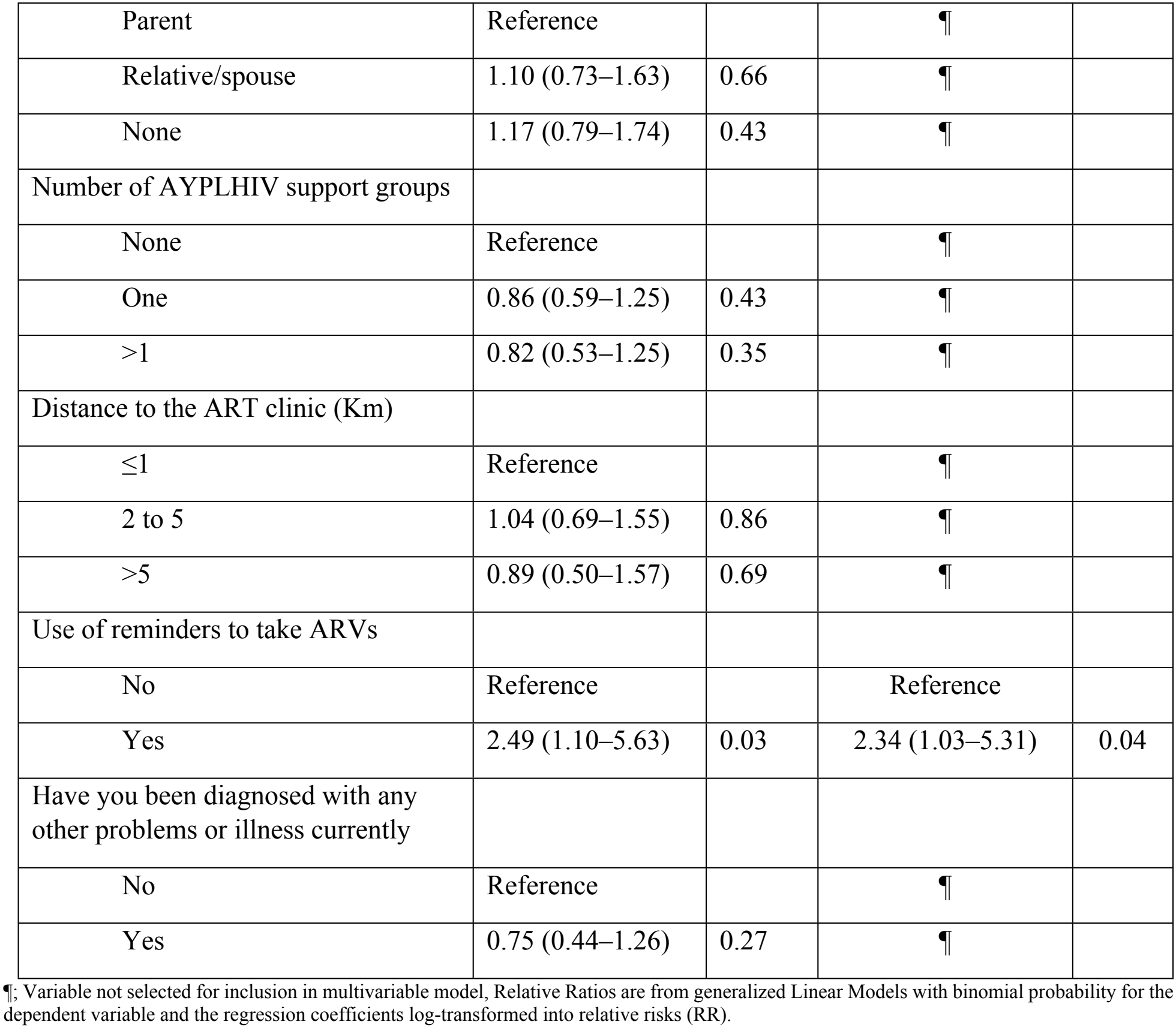
Factors associated with never missed ARVs in the last one month among AYPLHIV in Kilifi County (n=172).

| **Outcomes** | **Bivariate analysis** |  | **Multivariable analysis** |  |
|  | **Relative Risk** | **P-value** | **aRR** | **P-value** |
|---|---|---|---|---|
| CATS |  |  |  |  |
| Standard care | Reference |  | Reference |  |
| On CATS | 0.70 (0.49–0.98) | 0.04 | 0.73 (0.51–1.04) | 0.08 |
| Sex |  |  |  |  |
| Male | Reference |  | ¶ |  |
| Female | 1.10 (0.77–1.58) | 0.59 | ¶ |  |
| Age in years |  |  |  |  |
| <18 | Reference |  | ¶ |  |
| ≥18 | 1.23 (0.86–1.76) | 0.25 | ¶ |  |
| Education level |  |  |  |  |
| None | Reference |  | ¶ |  |
| Primary | 0.88 (0.55–1.40) | 0.59 | ¶ |  |
| Secondary | 0.94 (0.55–1.61) | 0.82 | ¶ |  |
| Tertiary | 0.65 (0.27–1.60) | 0.25 | ¶ |  |
| Currently in school |  |  |  |  |
| No | Reference |  | Reference |  |
| Yes | 0.78 (0.56–1.09) | 0.15 | 0.88 (0.62–1.24) | 0.46 |
| Religion |  |  |  |  |
| Christian | Reference |  | ¶ |  |
| Muslim | 0.85 (0.52–1.40) | 0.53 | ¶ |  |
| Years since HIV diagnosis |  |  |  |  |
| <5 | Reference |  | ¶ |  |
| 5 to 9 | 1.01 (0.63–1.62) | 0.97 | ¶ |  |
| ≥10 | 0.82 (0.56–1.21) | 0.32 | ¶ |  |
| Own a phone |  |  |  |  |
| No | Reference |  | ¶ |  |
| Own one | 1.08 (0.73–1.60) | 0.70 | ¶ |  |
| Access to one | 1.05 (0.67–1.63) | 0.84 | ¶ |  |
| Who do you live and share main meals with |  |  |  |  |
| Parent | Reference |  | ¶ |  |
| Relative/spouse | 1.18 (0.81–1.71) | 0.40 | ¶ |  |
| Stay alone | 1.29 (0.83–2.00) | 0.26 | ¶ |  |
| Who is the person taking care of you and reminding you to take your medication most frequently |  |  |  |  |
| Parent | Reference |  | ¶ |  |
| Relative/spouse | 1.10 (0.73–1.63) | 0.66 | ¶ |  |
| None | 1.17 (0.79–1.74) | 0.43 | ¶ |  |
| Number of AYPLHIV support groups |  |  |  |  |
| None | Reference |  | ¶ |  |
| One | 0.86 (0.59–1.25) | 0.43 | ¶ |  |
| >1 | 0.82 (0.53–1.25) | 0.35 | ¶ |  |
| Distance to the ART clinic (Km) |  |  |  |  |
| ≤1 | Reference |  | ¶ |  |
| 2 to 5 | 1.04 (0.69–1.55) | 0.86 | ¶ |  |
| >5 | 0.89 (0.50–1.57) | 0.69 | ¶ |  |
| Use of reminders to take ARVs |  |  |  |  |
| No | Reference |  | Reference |  |
| Yes | 2.49 (1.10–5.63) | 0.03 | 2.34 (1.03–5.31) | 0.04 |
| Have you been diagnosed with any other problems or illness currently |  |  |  |  |
| No | Reference |  | ¶ |  |
| Yes | 0.75 (0.44–1.26) | 0.27 | ¶ |  |

¶; Variable not selected for inclusion in multivariable model, Relative Ratios are from generalized Linear Models with binomial probability for the dependent variable and the regression coefficients log-transformed into relative risks (RR).

### Qualitative results

A total of 14 FGDs with AYPLHIV and 15 IDIs with health care workers and administrators were conducted. Five themes emerged from the qualitative data including barriers of treatment adherence, facilitators of treatment adherence, effectiveness of CATS strategy, challenges of CATS strategy and facilitators of CATS strategy.

#### Barriers of treatment adherence

Participants described some factors which hindered HIV infected youth from following through their treatment regimen including stigma, financial challenges, drug side effects, being tired of taking drugs, travel and a conflicting school schedule.

##### Stigma

Participants felt that stigma was a challenge both at home and school. Due to the fear of being isolated, they explained that they can’t take their drugs in presence of other people. In case there is no chance for them to have privacy then a dose would be missed.

> When I disclose to my friends in school or at home that I am HIV-infected, some will accept me while others will isolate me. At school especially boarding school, I can’t disclose to my teachers that I am HIV-infected because they may isolate me. This prevents me from taking drugs in presence of other people because I am not sure how they will take it. At home, if they do not know my situation, I can’t take my drugs because I am not sure how they will take it (FGD 12; participant 7)

##### Financial challenges

Participants explained that financial challenges had a negative impact on treatment adherence. Specifically, the challenges manifested when parents are not able to provide transport for their HIV infected youth to collect drugs from the clinic. Sometimes, the challenges involved inability to afford some utilities like watches that help the youth to take drugs on time. In other instances, there is no food in the house which poses a challenge as most participants described some discomfort including dizziness when the drugs are taken on an empty stomach.

> Your parent may not have money for your transport to the clinic to collect drugs… So, the parent has to struggle and by the time he gives you the money when you come to the clinic it’s like you are starting medication afresh because because tests will show you have deteriorated *(FGD 10; participant 4)*

##### Drug side effects

While participants were unanimous that the drugs are important in suppressing the virus, some experienced some side effects when they take the drugs and this discouraged them from taking them.

> The challenge is when I take the drugs I feel dizzy and get nauseated (FGD 1; participant 1)

##### Tired of taking drugs

Participants explained that at times one just gets tired of taking the drugs. This, to some, is because they do not see other people taking the same drugs but for them they have to take drugs daily for life so they get fed up.

> Sometimes he complains saying “I, the medicine madam, madam the medicine, am tired of it…” (KII 9; participant)

##### Travel

This was seen as an obstacle to treatment adherence especially when one is away and they are due to collect drugs from the clinic. Under these circumstances one would not go to the clinic until they return.

> Like if you are not around, you travelled …. you can skip taking drugs…. (FGD 8; participant 4)

##### Conflicting school schedule

Participants felt that school activities sometimes may pose a challenge to treatment adherence. Example, during exams, it may not be easy to go to the clinic to collect drugs as one would be busy either writing exams or revising for the next paper.

> Like if … you are at school and you have an examination…. you can skip collecting drugs…. (FGD 8; participant 4)

#### Facilitators of treatment adherence

Despite describing barriers to treatment adherence, participants equally identified factors that enhanced adherence. These include patient follow up, education from CATS/health workers, encouragement from CATS/health workers, patient support, being treated well by health workers and having a treatment support person.

##### Patient follow up

Participants felt that the regular follow ups by CATS kept them on toes in ensuring they adhered to treatment. Follow up included visits by CATS at home especially for patients who may have interrupted treatment to ensure they continued to take their drugs.

> They come [home] to check on us, they remind us to attend clinic and even to take our drugs by calling us (FGD 14; participant 6)

At times follow up involved CATS visiting patients at home or in school to deliver drugs in case the patient failed to collect drugs from the clinic.

> If you forget to come for drugs at the clinic when they come to visit you they bring the drugs for you (FGD 1; participant 6)

Where dates are almost due for a patient to collect drugs from the clinic, follow up would involve the CAT sending a short text message to the patient reminding them to come for the drugs on the due date and also just inquiring if the patient is currently taking the medication they have as required.

> Sometimes they [CATS] send sms to my mother asking if I have taken drugs (FGD 6; participant 2)

Finally, CATS also call patients directly reminding them to collect drugs from the clinic.

> They [CATS] remind us to come to the clinic [to collect drugs] and to take our drugs by calling us (FGD 14; participant 6)

##### Education from CATS/health workers

Participants acknowledged the teachings they receive from CATS and other health care workers on a wide range of issues including importance of adhering to treatment and how to take the drugs. They admitted that the knowledge gained was helping them continue taking the drugs.

> I was ignorant, I used to skip taking drugs so they [CATS] came and explained to me and became more knowledgeable about the drugs and now I no longer skip taking drugs (FGD 3; participant 8)

#### Encouragement form CATS/health workers

Participants admitted that CATS and other health workers continuously encouraged the youth to take their drugs. This helped them not to interrupt treatment even where they felt like giving up.

> They encourage us to take drugs (FGD 3; participant 8)

##### Patient support

Majority of participants felt that AYPLHIV encountered many challenges some of which could make them interrupt treatment. Through the CATS strategy, AYPLHIV were being supported example by being provided with watches and food so that they keep taking their drugs.

> We thank them [CATS] because if you have challenges at home, if you explain to the CAT, example drugs require that you eat, so they find an organization that can help you (FGD 5; participant 2)

##### Being treated well by health workers

Participants were unanimous that when AYPLHIV are treated well by health workers including CATS, they become more comfortable attending clinic to collect drugs.

> Those health workers treat you well…they tell you to take drugs faithfully and your health will improve… so you feel happy and continue to take the drugs…you won’t stop (FGD 1; participant)

##### Having a treatment support person

Participants explained that AYPLHIV who have someone close to them supporting them in managing treatment find it easier to follow through on their treatment regime. Support may include having a close family member remind them to take drugs or setting alarm to alert them on time to take drugs.

> You need to have someone close like a guardian to remind you because you normally forget so if you have a guardian to remind you so that you do not take drugs at 7 pm instead of 6 pm (FGD 9; participant)

#### Effectiveness of CATS strategy

Despite pointing out challenges that the CATS strategy was facing, participants felt that the strategy was effective. Specifically, they explained that the strategy was effective because it had improved adherence to treatment, it is peer-led, viral suppression had improved and stigma had reduced.

##### Treatment adherence improved

Participants explained that before the CATS strategy started there was high defaulter rate. The various activities under the CATS strategy have helped improved treatment adherence.

> I can say it [CATS strategy] has played a role of retention in our youth and adolescents and it has increased adherence [to treatment] among the youth (KII 11; health centre in charge)

##### Peer-led program

Participants felt that the CATS strategy is effective because it has helped AYPLHIV to open up about some of the challenges they face some of which hinder them from adhering to treatment. This is because the CATS who run the program are also AYPLHIV hence the AYPLHIV feel more comfortable opening up about their challenges to them. Thus, the program is peer-led.

> They disclose so many things to the CAT than me because he is their peer but if it’s me there are issues about the youth which they can’t disclose to me… so the number of defaulters has reduced (KII 10; health centre in charge)

##### Viral load suppressed

Due to improved adherence to treatment witnessed as a result of the CATS strategy, participants explained that there has been a corresponding increase in the number of AYPLHIV who are virally suppressed signifying the effectiveness of the strategy.

> CATS program is very effective, it has really supported in making sure adolescents and young people living with HIV attain viral load suppression (KII 2 participant-CASCO)

##### Stigma reduced

The effectiveness of the CATS program was also described in the context of a reduction in stigma.

> They [CATS] have removed the self-stigma in my life and improved my general life (FGD 11 participant)

#### Challenges of CATS strategy

Despite the positive sentiments about the CATS strategy because of its perceived effectiveness, participants acknowledged some challenges impacting on it including the small number of CATS, little or no pay for CATS and lack of a sustainability mechanism for the strategy.

##### Few CATS

While participants acknowledged the vital role played by CATS, they raised concern about the inadequate number of CATS at present. Some facilities served a huge number of AYPLHIV with only one CAT while others had none thus posing a challenge in ensuring that all AYPLHIV are reached.

> In our facility we have one CAT and that one CAT is not enough, that is the challenge … and we don’t want CATS to be in one facility only [we should have them in all facilities] (KII 6; teacher)

##### Little or no pay for CATS

Participants explained that the CATS were receiving a stipend which was not enough while in other instances they receive nothing. This was demoralizing to them given the important role they play.

> In terms of funding their stipend is very low (KII 15 CASCO)

##### Lack of a sustainability mechanism

Though government agencies both at the national and local level have a budget to support the CATS strategy, participants were worried that the budget was not sufficient to run all the activities of the strategy. The strategy mainly relies on support from partners thus raising questions about its sustainability after partners complete their term.

> I think the major challenge now is because they [CATS] were getting a stipend at the end of the month we may not be able to sustain that stipend (KII 14 CASCO)

#### Facilitators of CATS strategy

Though participants described challenges impacting implementation of the CATS strategy, they equally explained what they felt was enabling smooth running of the strategy including support from partners and availability of sustainability mechanisms.

##### Support from partners

Participants explained that non-governmental and other organizations were supporting the strategy through directly funding its activities as well as other forms of support. Due to the limited budgetary support to the strategy by government, participants felt that in the absence of the partners, some activities of the strategy may not run.

> Partners support with outreaches, transport, lunch during community activities where they go and identify young and adolescents that have been infected and link them to facilities (KII 4; CCC in charge)

##### Presence of a sustainability mechanism

Though the overall feeling of the participants was that the CATS strategy could not run optimally without partner support due to limited budgetary support from government agencies, some participants felt the current support from government was a step towards sustainability of the program in the absence of the partners (Table 4).

> They [local government authorities] support by giving resources such as vaccines, condoms and other supplies whenever we go for outreaches (KII 4; CCC in charge)

**Table 4:**
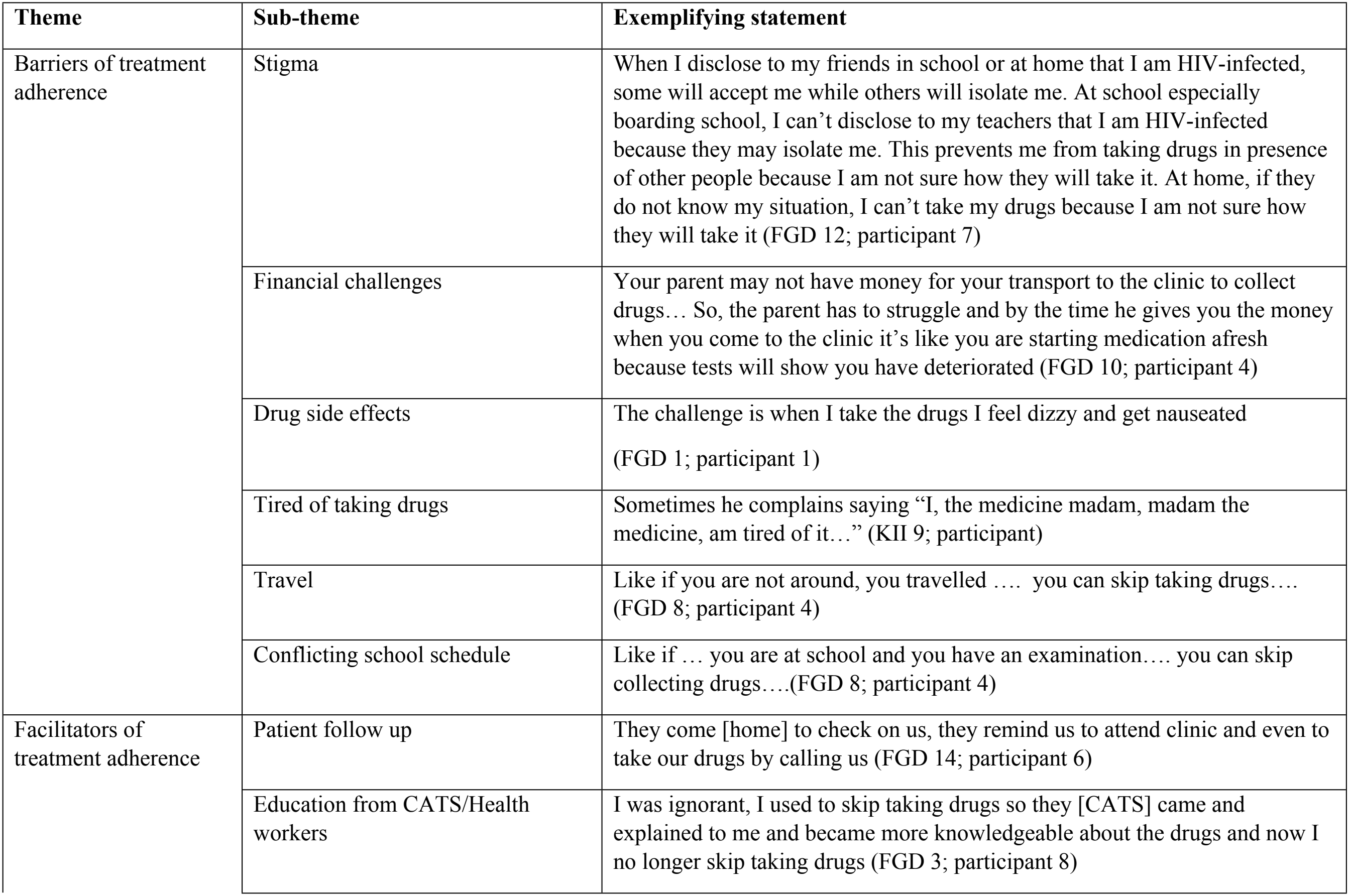
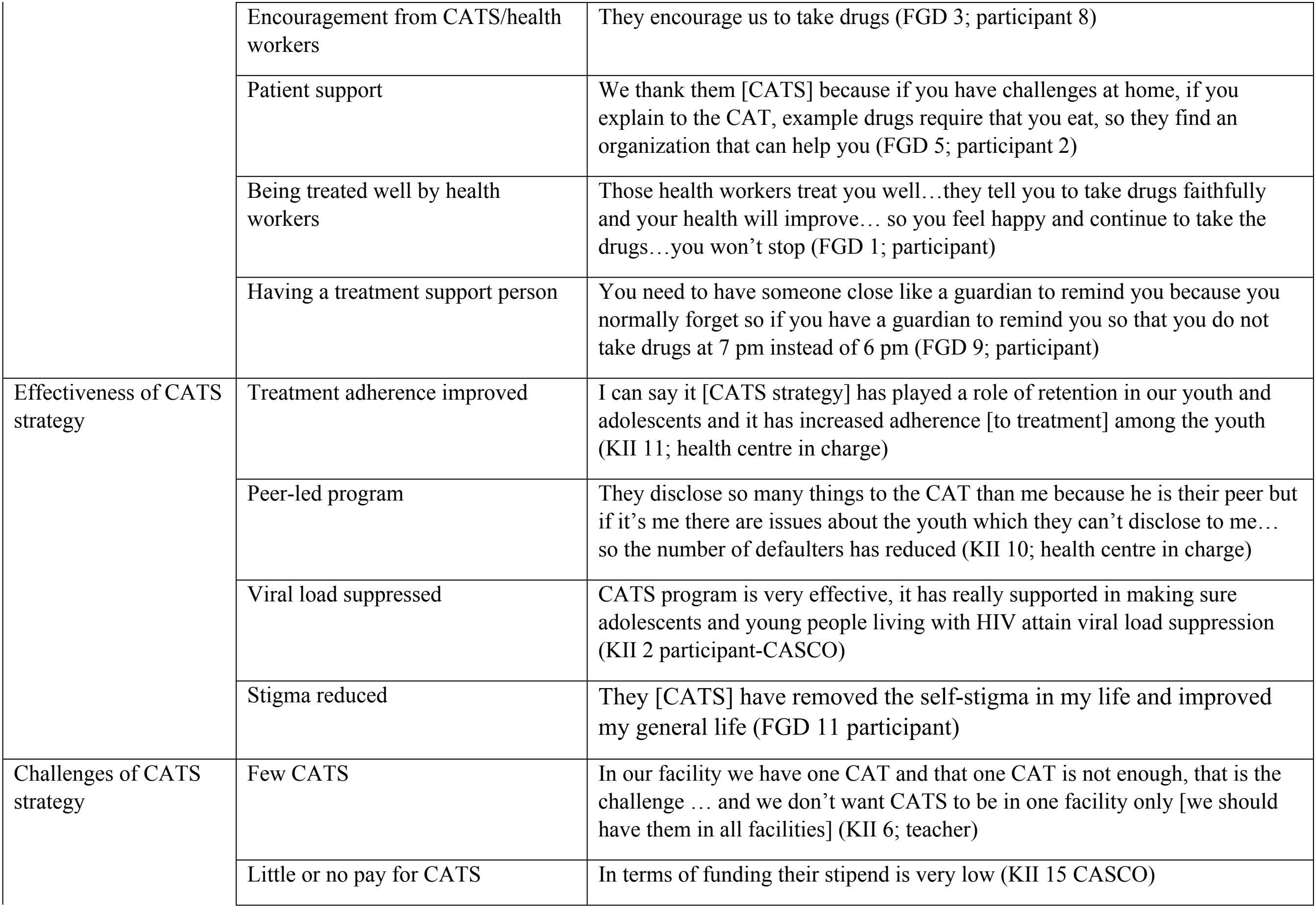
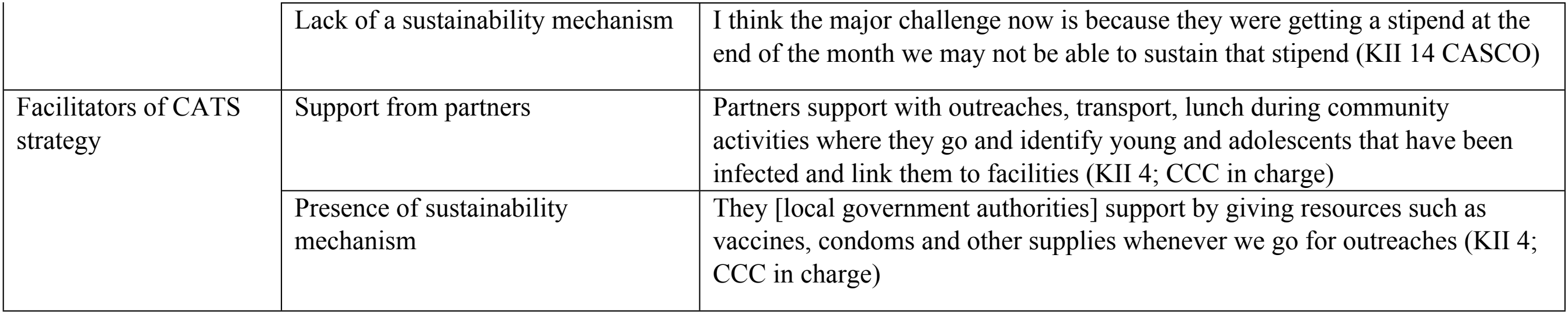
Summary of qualitative findings illustrating themes, sub themes and participants exemplifying statements.

## Discussion

In this mixed-methods study of adolescents and young people living with HIV (AYPLHIV) in Kilifi County, Kenya, CATS support was associated with fewer missed antiretroviral (ARV) doses in the preceding month compared with standard care in the unadjusted analysis. However, this association was attenuated after adjustment for potential confounders and was no longer statistically significant. Although a higher proportion of participants receiving CATS support reported 100% adherence than those receiving standard care (77% versus 67%), this difference was also not statistically significant. Furthermore, participants receiving CATS support were less likely to report missing ARV doses but were also less likely to report following their scheduled treatment routine in the preceding month. Taken together, these findings suggest that CATS may offer potential benefits for supporting medication adherence, but the evidence from this study does not establish an independent association between CATS and improved adherence after accounting for other factors. The findings also highlight the importance of examining adherence as a multidimensional behaviour that includes taking medication consistently and maintaining scheduled treatment routines.

Use of reminders to take ARVs was associated with higher risk of missing ARVs. Generally, most studies have reported that reminders increase adherence to ARVs. For example, a randomized controlled trial of non-medication adherent adolescents living with HIV in Nigeria reported that end of study viral load values between control and intervention arms had a mean difference of 0.66 (95% CI: 0.26-1.06; p=0.001) suggesting that the reminder increased adherence [30]. Another study from Uganda that assessed the effectiveness of a text-based reminder on increasing treatment adherence among youth living with HIV reported that the intervention group had 2.4 percentage points higher adherence than the control group [31]. None the less, some studies have reported that reminders increase risk of missing ARVs, just like the current study [32, 33]. Our finding that reminders were associated with increased risk of missing ARVs should be interpreted cautiously. Rather than indicating that reminders undermine adherence, this finding may reflect the targeted use of reminders among young people who already experience difficulties adhering to treatment. Because the study was observational, the temporal relationship between reminder use and missed doses may be unclear. Further research should explore how reminders are used within CATS and standard care, including whether they are introduced in response to existing adherence challenges and whether their effectiveness varies according to young people’s needs.

Sociodemographic factors were not associated with treatment adherence. A recent study from Malawi that enrolled adolescents aged 10-19 years old equally found that sex, a sociodemographic factor was not associated with treatment adherence [34]. However, a Ugandan study that enrolled HIV infected adolescents aged below 14 years found an association between age and treatment adherence [35]. This variation could be explained by differences in outcome definition. Specifically, in the current study, adherence was defined as self report of not missing to take ART in the last month while in the Ugandan study, optimal adherence was defined as no missed ART doses in the last 7 days as reported by the care giver.

The qualitative findings provide insight into how the CATS strategy may support antiretroviral therapy (ART) adherence among adolescents and young people living with HIV (AYPLHIV), while also highlighting barriers that may limit its effectiveness. Participants described CATS as beneficial through regular follow-up, treatment education, encouragement, and practical support.

These activities appeared to help young people remain engaged in care, remember their medication, and overcome some of the difficulties associated with treatment. The peer-led nature of the strategy was particularly valued because young people felt more comfortable disclosing their challenges to CATS, who shared similar experiences of living with HIV, than to other healthcare providers. Participants also perceived improvements in treatment adherence, viral suppression, and self-stigma following implementation of the strategy. These findings suggest that CATS may contribute to adherence not only through reminders but also by providing trusted relationships, accessible support, and a safe space to discuss challenges associated with lifelong treatment.

However, the quantitative findings suggest that the perceived benefits of CATS should be interpreted cautiously. Although participants receiving CATS reported fewer missed ARV doses in the unadjusted analysis, the association was attenuated after adjustment and was no longer statistically significant. The qualitative findings nevertheless help explain why CATS may remain valuable despite the lack of a statistically significant adjusted association. Adherence is influenced by multiple interconnected factors, some of which may be addressed through peer support while others require broader social, economic, and health-system responses. The findings therefore suggest potential benefits of CATS, but do not establish that the strategy independently improves adherence in this study.

However, the qualitative findings identified stigma, financial difficulties, medication side effects, treatment fatigue, travel, and competing school commitments as important barriers to adherence. A qualitative study from Namibia equally reported that stigma, poverty and boarding school were barriers to treatment adherence [36]. The current study was conducted in Kilifi County, which is one of the counties with highest population of overall poor people as they account for 24.2% of all the poor individuals in the country [37]. This may explain the finding that financial challenges were hindering adherence to treatment. The effect of these financial challenges is that an AYPLHIV may not have transport to the clinic to collect drugs. Sometimes they lack food thus experience discomfort when they take medications on an empty stomach. The finding on financial challenges implies that AYPLHIV need support which may include cash transfers. The finding on stigma, tired of taking drugs and drug side effects imply that more education campaigns and counselling are needed to get rid of the stigma and enhance understanding of the drugs.

The association between reminder use and a higher risk of missed ARV doses in the adjusted analysis should also be interpreted carefully. The qualitative findings indicate that reminders through calls, text messages, and follow-up visits were important components of CATS. It is possible that reminders were more frequently used for young people already experiencing adherence difficulties, rather than reminder use itself increasing the likelihood of missed doses. This possibility is consistent with the role of reminders as a response to identified needs, although the present study cannot establish this explanation. Future evaluations should examine when reminders are initiated, who receives them, and whether they are followed by improvements in adherence over time.

Importantly, despite the endorsement of the CATs strategy, the qualitative findings suggest that the strategy faces challenges that negatively impact its effectiveness. These include few CATs, little or no pay for CATs and absence of mechanisms to ensure the strategy is sustainable. These findings imply that the government of Kenya needs to support the CATs strategy even more if it is to realize its objectives. The Kenyan government introduced the community health strategy in 2006, establishing community health workers as a key component of level one primary health care. With the push towards universal health coverage, the government, in 2023 expanded community-based health care by recruiting more community health promoters (formerly community health workers) and putting them on pay [38]. This was a departure from the past as community health workers were not paid. With the challenges facing the CATs strategy, especially on their remuneration, it may help if government also puts CATs on pay.

Overall, the findings indicate that CATS is a promising approach for providing peer-based and practical support to AYPLHIV, but its potential to improve adherence may depend on both the quality and continuity of programme implementation and its ability to address wider barriers to treatment. Strengthening CATS should therefore involve maintaining regular, confidential follow-up and supportive peer relationships while improving responses to stigma, food insecurity, transport difficulties, medication side effects, and competing school demands. Further longitudinal or controlled evaluations could establish more clearly whether, and under what circumstances, CATS improves adherence and other treatment outcomes.

An important strength of this study is the use of a mixed methods design. Integration of quantitative and qualitative components provided a more comprehensive understanding of the factors influencing ART adherence. Specifically, the qualitative findings provided context that helped explain the quantitative findings [39–42]. However, the study recruited 172 participants, below the estimated minimum sample size of 214, which may have reduced statistical power to detect differences between the groups and increased the uncertainty of the estimates. Furthermore, the observational design limits causal interpretation; therefore, the observed associations between CATS participation and ART adherence cannot be interpreted as evidence that CATS caused improvements in adherence. Residual confounding may also have influenced the observed associations.

## Conclusion

This study highlights the potential benefits of the Community Adolescent Treatment Supporters (CATS) strategy in supporting ART adherence among adolescents and young people living with HIV in Kilifi County, Kenya, although the adjusted association was not statistically significant. Integrating peer-led, youth-friendly support into HIV services should be considered alongside interventions addressing stigma, financial barriers, and treatment fatigue. Sustainable implementation requires government ownership and funding for CATS recruitment, training, remuneration, and supervision. Further controlled evaluations are needed to establish the effectiveness and cost-effectiveness of the strategy.

## Acknowledgement

We sincerely thank all the study participants for volunteering to take part in the study.

## Data availability Statement

The study anonymized data underlying the results presented are available in the supporting materials (**S1 File**).

## Author contributions

**Conceptualization:** Stevenson K. Chea, Moses M. Ngari, Geoffrey Katana, Osman A. Abdullahi

**Data curation:** Fredrick M. Thuva, George U. Onyango, Stevenson K. Chea, Geoffrey Katana

**Formal analysis:** Stevenson K. Chea, Moses M. Ngari

**Investigation:** Geoffrey Katana, Moses Ngari, Stevenson K. Chea

**Methodology:** Stevenson K. Chea, Moses M. Ngari, Geoffrey Katana, Christine M. Mwamsidu, Osman A. Abdullahi.

**Project administration:** Christine M. Mwamsidu, Deche Sanga, Catherine Kamau, Fredrick M. Thuva

**Supervision:** Osman A. Abdullahi, Catherine Kamau, Christine M. Mwamsidu

**Validation:** Osman A. Abdullahi, Stevenson K. Chea, Deche Sanga, Catherine Kamau, George U. Onyango, Geoffrey Katana, Fredrick M. Thuva

**Visualization:** Stevenson K. Chea, Moses M. Ngari

**Writing-original draft:** Stevenson K. Chea, Moses M. Ngari

**Writing-review & editing:** Stevenson K. Chea, Moses M. Ngari, Geoffrey Katana, Christine M. Mwamsidu, Deche Sanga, George U. Onyango, Catherine Kamau, Fredrick M. Thuva, Osman A. Abdullahi.

---

S1 File: minimal data set

